# Effect of implementing an open science checklist during peer review on research reproducibility in biomedical journals: a randomised controlled trial

**DOI:** 10.64898/2026.12.19.26370974

**Authors:** Ayu Putu Madri Dewi, Melissa L Rethlefsen, Sara Schroter, Florian Naudet, Constant Vinatier, Nicholas J DeVito, Monika Varga, Ka Hin Tai, Mathieu Repiquet, Cédric Lemarchand, István Kertész, Anne Floor Holtrop, Inge Stegeman, Gowri Gopalakrishna, Mariska M. G. Leeflang

**Affiliations:** Department of Epidemiology and Data Science, Amsterdam UMC, Amsterdam, Netherlands; Health Sciences Library and Informatics Center, University of New Mexico, Albuquerque, New Mexico, United States of America; The BMJ, London, UK; Univ Rennes, CHU Rennes, Inserm, EHESP, Irset (Institut de recherche en santé, environnement et travail) – UMR_S 1085, F-35000, Rennes, France; Institut Universitaire de France, Paris, France; Bennett Institute for Applied Data Science, Nuffield Department of Primary Care Health Sciences, University of Oxford, Oxford, the United Kingdom of Great Britain and Northern Ireland; Institute of Animal Sciences, Hungarian University of Agriculture and Life Sciences, Guba, Kaposvar, Hungary; Université Paris-Saclay, UVSQ, Inserm, CESP, Paris, France; Institute of Food Science and Technology, Hungarian University of Agriculture and Life Sciences, Budapest, Hungary; Laboratory Genetic Metabolic Diseases, Amsterdam UMC, University of Amsterdam, Amsterdam, Netherlands; Core Facility Metabolomics, Amsterdam UMC location University of Amsterdam, Amsterdam, Netherlands; Department of Otorhinolaryngology and Head & Neck Surgery University Medical Center Utrecht, Utrecht, Netherlands; Brain Center, University Medical Center Utrecht, Utrecht, Netherlands; Department of Epidemiology, Faculty of Health, Medicine, and Life Sciences Maastricht University, Maastricht, Netherlands; Research Integrity and Certification, Elsevier B.V. Amsterdam Netherlands

## Abstract

**Objectives:** To assess whether implementing an open science checklist during peer review improves the reproducibility of research findings in biomedical journals.

**Design:** Parallel-group, superiority randomised controlled trial with 1:1 allocation.

**Setting:** Two participating biomedical journals: *The BMJ* and *BMJ Open*.

**Participants:** 400 manuscripts undergoing peer review at *The BMJ* (n=43) and *BMJ Open* (n=357) were randomised. Of these, 212 (53%) were resubmitted after revision (118 intervention, 94 control).

**Intervention:** In the intervention arm, the study team assessed open science practices using a checklist during peer review; the control arm underwent usual peer review.

**Main outcome measures:** The primary outcome was reproducibility of primary findings, assessed using available data and/or code and reported analytical methods. Manuscripts rejected, withdrawn or expired before outcome assessment were classified as not reproducible in the intention-to-treat analysis. The secondary outcome was a description of the combinations of data and code shared by reproducible manuscripts (data only, code only, or both). Open data and/or open code sharing between arms was explored in a post-hoc analysis.

**Results:** Under the intention-to-treat analysis, reproducibility was achieved in 4/200 (2.0%) intervention and 1/200 (0.5%) control manuscripts (absolute risk difference (ARD) 1.50 percentage points, 95% CI −0.97 to 4.59; P=0.37). Among the 212 revised manuscripts, five were reproducible. Of these, two shared data and code, while three shared data only. Post-hoc exploratory analysis showed higher open data and/or open code sharing in the intervention arm than in the control arm among revised manuscripts (33/118, 27.97% vs 12/94, 12.77%; ARD 15.20 percentage points, 95% CI 4.29 to 25.67).

**Conclusions:** Only five of 212 revised manuscripts were reproducible. The intervention arm showed a numerically higher proportion of reproducibility, but the confidence interval does not rule out no difference. The lower-than-planned number of manuscripts proceeding to outcome assessment (212 versus the planned sample size of 260), due to rejection, withdrawal, or expired during peer review, reduced the precision of the estimated intervention effect. Overall, the number of reproducible manuscripts was very low and using a checklist may not lead to substantial improvement.

**Study registration:** Open Science Framework (OSF), https://doi.org/10.17605/OSF.IO/ZNQ28.

## 1 Background

Biomedical research guides clinical practice and healthcare policy, so the reliability of published findings is essential [1]. Three related but distinct principles, i.e., transparency, openness, and reproducibility, underpin that reliability. Transparency refers to the complete and clear reporting of study methods, analytic decisions, and conflicts of interest, allowing readers to judge how conclusions were reached. Openness refers to making research outputs, including publications, data, code, and materials, publicly accessible for scrutiny and reuse. Openness is what makes reproducibility feasible in practice. Reproducibility refers to the ability of independent researchers to obtain consistent results using the same data and methods, and requires access to the underlying data and analysis code [2, 3]. When biomedical studies lack transparency and openness, their findings are difficult to verify and reproduce, which may result in spurious findings and misguided clinical decisions [4].

Journal peer review is one method for maintaining the quality and integrity of scientific literature [5]. Some biomedical journals have introduced policies requiring authors to provide data and code availability statements, while other journals have gone even further [6]. For example, *The BMJ* requires authors to share the data underlying clinical trials, and the code underlying any research that uses code, as a condition of publication [7]. Despite these policies, adherence to open science practices in some journals remains variable [8, 9]. Numerous tools, such as transparency guidelines and computational checks have been introduced to assist journals in improving transparency and reproducibility [10, 11]. Building on these efforts, we developed an open science checklist that gives reviewers and editors a structured way to assess whether these practices are followed, and that encourages authors to address them before publication. We tested this checklist in biomedical journals that already have data and code sharing policies.

We hypothesised that adding an open science checklist to the peer review process could increase the adoption of open science practices with particular emphasis on open data and open code that support reproducible findings.

We conducted a randomised controlled trial to assess whether using an open science checklist during peer review improves the reproducibility of research findings in biomedical journals. To assess this outcome, we measured outcome reproducibility by repeating a study’s analysis using the original data and/or code, and method and trying to obtain consistent results [3].

## 2 Materials and methods

We report this study according to the CONSORT (CONsolidated Standards Of Reporting Trials) statement 2025 checklist [12]. See the completed checklist in Supplementary Materials, Annex 1.

### 2.1 Registration and protocol

This trial study was registered on 31 October 2024, in the Open Science Framework (OSF), before randomisation on 03 March 2025. The protocol registration including the statistical analysis plan were reported according to Standard Protocol Items: Recommendations for Interventional Trials (SPIRIT) reporting guidelines [13], and can be accessed in OSF (https://osf.io/b5g6y/overview).

### 2.2 Trial design and setting

We conducted a pragmatic, two-arm, parallel-group, superiority randomised controlled trial, with manuscripts allocated 1:1 to the intervention (open science checklist) or control arm [14]. The trial was conducted in *The BMJ* and *BMJ Open*, both of which have editorial policies requiring data availability statements and enforcing or encouraging the sharing of analytical code for clinical trials at the publication stage [7]. For feasibility reasons, we assessed the effect of the checklist after the first round of reviews rather than at final publication, because the study timeline was limited and manuscripts could not be followed until publication.

### 2.3 Eligibility criteria

Eligible manuscripts included those reporting on experimental, observational, or systematic review designs that incorporated a quantitative analysis. Manuscripts reporting study protocols, commentaries, or fully qualitative research without quantitative analysis were excluded. Prior to beginning the study, the randomisers (MLR and APMD) piloted the screening process using manuscripts sent out for peer review by the same journals during a one-month period to refine and calibrate the application of the inclusion and exclusion criteria.

### 2.4 Randomisation

Submitted manuscripts first underwent an initial editorial assessment by *The BMJ* and *BMJ Open* editors for scope and other basic checks. Manuscripts sent for peer review were assessed for eligibility by two researchers (APMD and MLR), who also recorded baseline characteristics in an electronic case report form and performed the randomisation.

Block randomisation with block sizes of 4, 6, and 8 was used to maintain balanced allocation between the two study arms. The first randomiser (APMD) generated the randomisation sequences in advance using the ‘randomizeR’ library in R software version 4.5.2 and prepared separate allocation lists for each journal. A second randomiser (MLR) independently screened all incoming manuscripts for eligibility on a daily basis and assigned eligible manuscripts sequentially according to the pre-generated allocation lists.

### 2.5 Blinding

All submitting authors at *The BMJ* and *BMJ Open* are routinely informed that BMJ Group has a research programme and that their manuscript may be entered into a research study; submitting authors are given the opportunity to opt out of the programme. BMJ Group’s privacy notice also states that BMJ Group does quality improvement work as a legitimate business interest and all authors and reviewers need to indicate that they have read this on entering the manuscript submission system. Authors were not informed that their manuscripts were part of this specific study to minimise the risk of bias and reduce the likelihood of changes in author behaviour due to awareness of study participation. This study was done as quality improvement of routine editorial processes at the journals under a research agreement with BMJ Group.

Outcome assessors (CV, NJD, AFH) were blinded to allocation (intervention or control), and response letters were withheld from them for this purpose. They did not contact authors to resolve issues encountered during reproducibility checks, which maintained blinding and ensured that all manuscripts were assessed in the same way, without additional assistance.

### 2.6 Intervention

Manuscripts allocated to the intervention arm underwent, in addition to standard peer review, an assessment using a structured open science checklist. The results of this assessment were documented in a standardised feedback letter (Box 1) and uploaded to the journal’s manuscript submission system to be shared with authors alongside the peer reviewer reports when the editorial decision was given. The OSIRIS team developed this checklist before the study by adapting a consensus study of open science practices in biomedicine [15]. Checklist items include availability of protocol (pre)registration, open material, open data, open code, citation to material, citation to data, citation to code, software and tools, open access, use of reporting checklist, and preprint. Before use, the study team pilot tested the checklist and found moderate inter-rater reliability (κ = 0.60; the data and code used for the pilot testing are available in the repository cited in the Data and code availability section). Detail on how these predefined open science checklist items were selected was provided in the study protocol (https://osf.io/b5g6y/overview).

Study team members who performed the open science checks in the intervention arm (MV, KHT, MR, CL, IK, GG, ML) were given instructions on how to use the checklist. The standardised feedback letter gave item-specific comments on each checklist item. Items that were adequately reported were marked “OK”. Items that did not apply to a study were marked “NA” (not applicable); for example, open data was marked “NA” for simulation studies that use only code and require no data. For items that were missing or incompletely reported, authors received a standardised comment asking them to provide the missing information.

##### Box 1. Standardised feedback letter containing the open science checklist comprising 12 items, with item number 6 consisting of three separate items.

**Manuscript Title: ….**

Dear authors,

I am an Open Science researcher, who has checked your manuscript for its adherence to a number of Open Science practices.

Below you find the checklist that I used to assess your manuscript for adherence to a number of these practices.

Based on this assessment, I would suggest the following refinements/additions:

[Instructions to intervention arm team: please remove this comment and delete the appropriate statements below that are NOT relevant to your assessment]

1. Availability of a protocol: OK / Please provide a (link to the) the protocol.
2. (Pre-)registration: OK / Please provide information on whether and where the study was (pre-)registered.
3. Open Materials: N/A / OK / Please provide whether and how the materials used in your study can be shared.
4. Open Data: N/A / OK / Please provide a statement about whether and where the data used for this study can be accessed / Given the confidentiality of the data, please specify whether de-identified, metadata, or a subset of the data can still be made publicly available. *Note, if this paper is accepted, you will be required to add a data availability statement and may be required to share data by BMJ/BMJ Open Policy. For more information, please see:* https://authors.bmj.com/policies/data-sharing/; https://bmjopen.bmj.com/pages/authors
5. Open Code: OK / Please provide (a link to) the code used for the analyses in this study. *Note that for papers accepted at The BMJ you will be required to provide a supplementary file with the code if this paper is accepted. For more information, please see Data sharing section on the website:* https://authors.bmj.com/policies/data-sharing/ *(The BMJ);* https://bmjopen.bmj.com/pages/authors *(BMJ Open)*
6. Citations: OK / Please provide citations for your materials / data / codes.
7. Software and tools used are described: OK / Please explicitly mention which software and tools were used in your study, including references to versions.
8. Open access publication: OK (The BMJ and BMJ Open are Open Access)
9. Reporting checklist provided: N/A / OK / Please provide the correct completed reporting checklist (see e.g. https://www.equator-network.org/reporting-guidelines/).
10. Preprint: OK / Please state explicitly whether and where the preprint of this study can be found.

Additional comment: [delete if no additional comment]

### 2.7 Comparator

Manuscripts allocated to the control arm underwent the journal’s usual peer review process without the additional intervention of performing the open science checklist assessment. Authors received the journal’s routine editorial and peer reviewer comments only, with no specific structured feedback on open science checks as mentioned in Box 1.

### 2.8 Outcomes

The primary outcome was the reproducibility of the revised manuscripts’ primary findings. We adopted the European Union’s definition of reproducibility, which refers to obtaining the same results as the originators of specific scientific findings using the same data and methods [3]. Accordingly, we assessed whether the primary findings reported in each revised manuscript could be reproduced using the available data and/or code and the reported analytical methods. A manuscript was considered reproducible if the primary findings in the reproducibility assessment were the same as the primary findings in the revised manuscript. Further details on how this definition was operationalised are provided in Supplementary Materials, Annex 2.

The secondary outcomes were a description of the data and code shared in reproducible manuscripts and whether these were sufficient to reproduce the primary findings. In exploratory post hoc analysis, we compared the frequency of open data and/or open code sharing in the revised manuscripts between the intervention and control arms.

### 2.9 Harms

We did not anticipate any adverse events or unintended harms from the intervention. The feedback letter (Box 1) addressed only the reporting of open science practices and did not comment on the scientific quality or editorial suitability of the manuscripts. It can be regarded as an additional, specialised review focused on open science reporting. As the letter was uploaded to the manuscript tracking systems they were visible to the handling editors. Editors were not required to consider the letter in their decisions but could use it as they saw fit. Editorial decisions remained entirely the responsibility of the journal editor and we did not evaluate whether the checklist influenced them.

To protect authors’ confidentiality, we did not publish original manuscript identifiers or any information that could identify authors or manuscripts.

### 2.10 Sample size

As no previous studies were available to inform the expected effect, we assumed that the checklist would have 20% improvement with an increase in the reproducibility of primary findings from 50% in the control arm to 70% in the intervention arm. Using a two-sided significance level of 5%, 90% power, and 1:1 allocation, we required 260 manuscripts (130 per arm). The calculation did not include attrition such as rejection or withdrawal before first revision. During recruitment, the target was increased to 400 manuscripts to allow for anticipated attrition. The sample size was calculated in R software version 4.3.2, as detailed in the protocol (https://osf.io/b5g6y/overview).

Recruitment was performed in 2 months (03 March–18 April 2025) or at least until the target sample was reached. No interim analyses were planned. Manuscripts were followed for up to 12 months after randomisation. Manuscripts that did not receive a first revision invitation or were not resubmitted, including those recorded as rejected, withdrawn, or expired in the editorial system, did not proceed to outcome assessment, because no revised manuscript was available for assessment.

### 2.11 Statistical methods

We used descriptive statistics to summarise the characteristics of the included manuscripts. Data including journal name and study design by study arm were reported as frequencies and percentages.

The primary analysis, which is an intention-to-treat analyses, was calculated as the difference in the proportion of manuscripts with reproducible primary findings between the intervention and control arms [13]. Manuscripts that did not complete the first revision stage because they were rejected, withdrawn, or expired were classified as not reproducible. The intervention effect was expressed as the absolute risk difference (ARD) between the two arms, with a 95% confidence interval and p-values. An ad hoc per-protocol analysis was also conducted, restricting the analysis to manuscripts that were revised.

For secondary analyses, we examined the availability of open data and open code among reproducible manuscripts, with findings reported narratively. For the post-hoc exploratory analysis, we compared the difference of the open data and/or open code sharing practices between the two arms and reported the proportion and absolute risk difference.

Outcome assessors completed the reproducibility assessments for all manuscripts that completed first revision and therefore we did not need to account for missing outcome data.

All data was collected and stored in a secure Google Drive folder managed by BMJ Publishing Group. Statistical analyses were performed using R version 4.5.2 (https://www.r-project.org/).

### 2.12 Changes to trial protocol

The original protocol (version 1, 16 October 2024) incorrectly referred to stratified randomisation, however stratification was neither intended nor used, and this was corrected in version 2 (31 March 2025). We did not have a stratification variable of interest in our analysis. We included more than one journal as this allowed us to reach the target sample size within the recruitment timeline, and the participating journals were analysed together.

Two checklist items of ‘open code’ and ‘code availability’ in the protocol were combined into a single checklist item for practical reasons, as code was evaluated automatically to be ‘open’ whenever it was available.

### 2.13 Patient and public involvement

Patients and members of the public were not involved in the design, conduct, reporting, or dissemination plans of this study.

## 3 Results

Between 03 March and 18 April 2025, we initially screened 518 manuscripts and excluded 118 because they were ineligible or duplicates. At the end of the recruitment period, 400 manuscripts were included in the study, with 200 in the intervention arm (22 from *The BMJ* and 178 from *BMJ Open*) and 200 in the control arm (21 from *The BMJ* and 179 from *BMJ Open*). Of these, 118 (59.0%) in the intervention arm and 94 (47.0%) in the control arm proceeded to outcome assessment. The remaining 188 manuscripts were recorded as rejected, withdrawn, or expired in the journal systems, comprising 29 from *The BMJ* and 159 from *BMJ Open* (Figure 1). See detailed Figure of manuscript status in Supplementary Materials, Annex 3, Figure 1.

**Figure 1.**
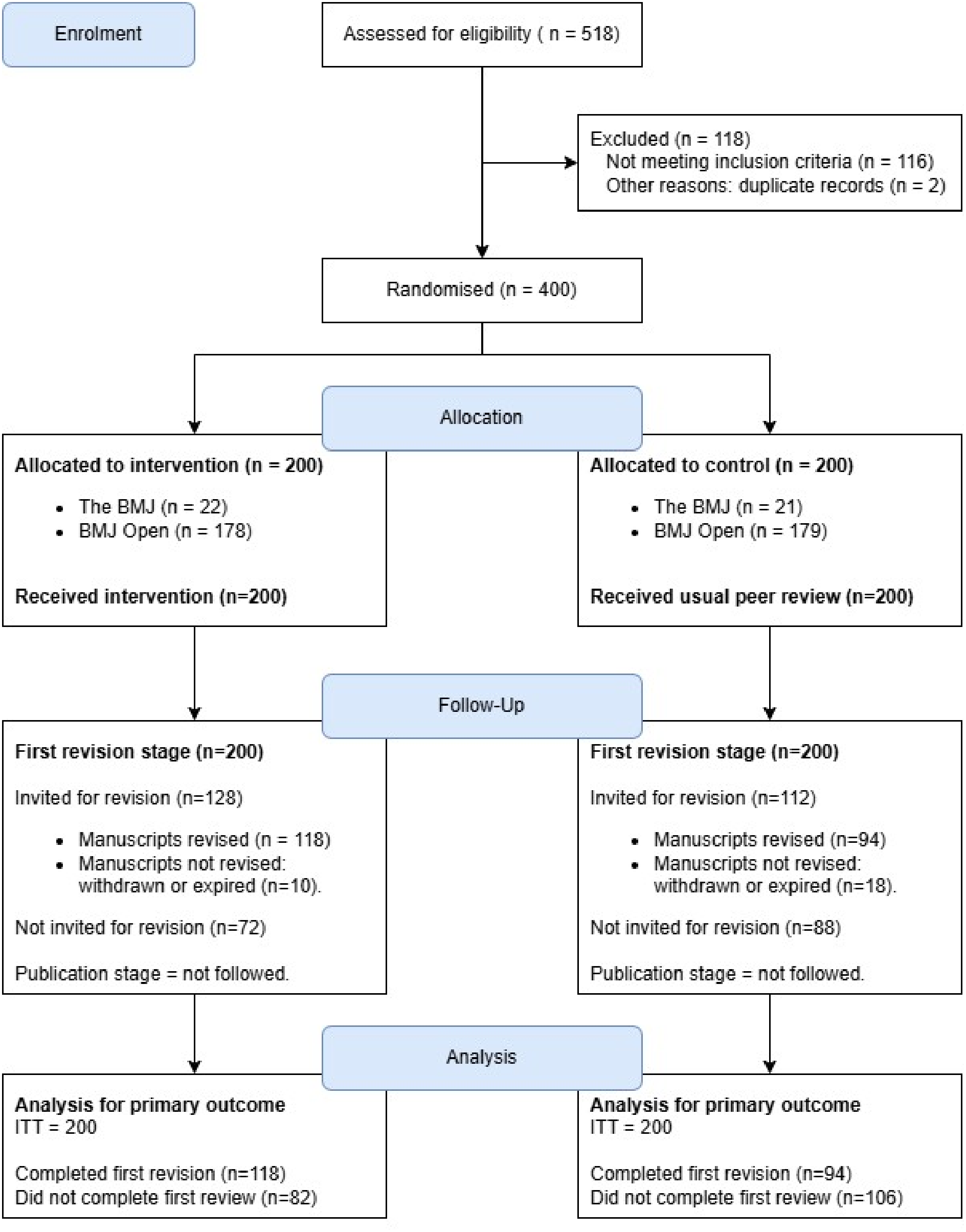
CONSORT flow diagram [12].

### 3.1 Study characteristics

A total of 400 manuscripts were included in the trial, of which 357 (89.25%) were submitted to *BMJ Open* and 43 (10.75%) to *The BMJ*. Most manuscripts were observational studies (76.50%, 306 of 400), followed by systematic reviews (15.50%, 62 of 400), randomised controlled trials (5.00%, 20 of 400), mixed-methods studies (2.00%, 8 of 400), and non-randomised intervention studies (1.00%, 4 of 400) (Table 1).

**Table 1.** Baseline characteristic of included manuscripts.

| **Characteristic** | **Intervention**<br>**N = 200** | **Control**<br>**N = 200** | **Overall**<br>**N = 400** |
|---|---|---|---|
| Journal |  |  |  |
| BMJ Open | 178 (89.00%) | 179 (89.50%) | 357 (89.25%) |
| The BMJ | 22 (11.00%) | 21 (10.50%) | 43 (10.75%) |
| Study Design |  |  |  |
| RCT | 13 (6.50%) | 7 (3.50%) | 20 (5.00%) |
| Observational | 152 (76.00%) | 154 (77.00%) | 306 (76.50%) |
| Systematic Review (with Meta-analysis) | 30 (15.00%) | 32 (16.00%) | 62 (15.50%) |
| Mixed-methods (with quantitative) | 3 (1.50%) | 5 (2.50%) | 8 (2.00%) |
| Experimental Non-RCT | 2 (1.00%) | 2 (1.00%) | 4 (1.00%) |

### 3.2 Reproducibility of primary findings

The primary outcome was reproducibility of the primary findings (Figure 2). This could be achieved in five manuscripts, including four in the intervention arm and one in the control arm. Following the intention-to-treat analysis, reproducibility of primary findings was achieved in 2.00% of the manuscripts (4 out of 200) in the intervention arm, compared to 0.50% in the control arm (1 out of 200). The absolute risk difference (ARD) was 1.50 percentage points (95% CI, −0.97 to 4.59 percentage points, p = 0.37).

**Figure 2.**
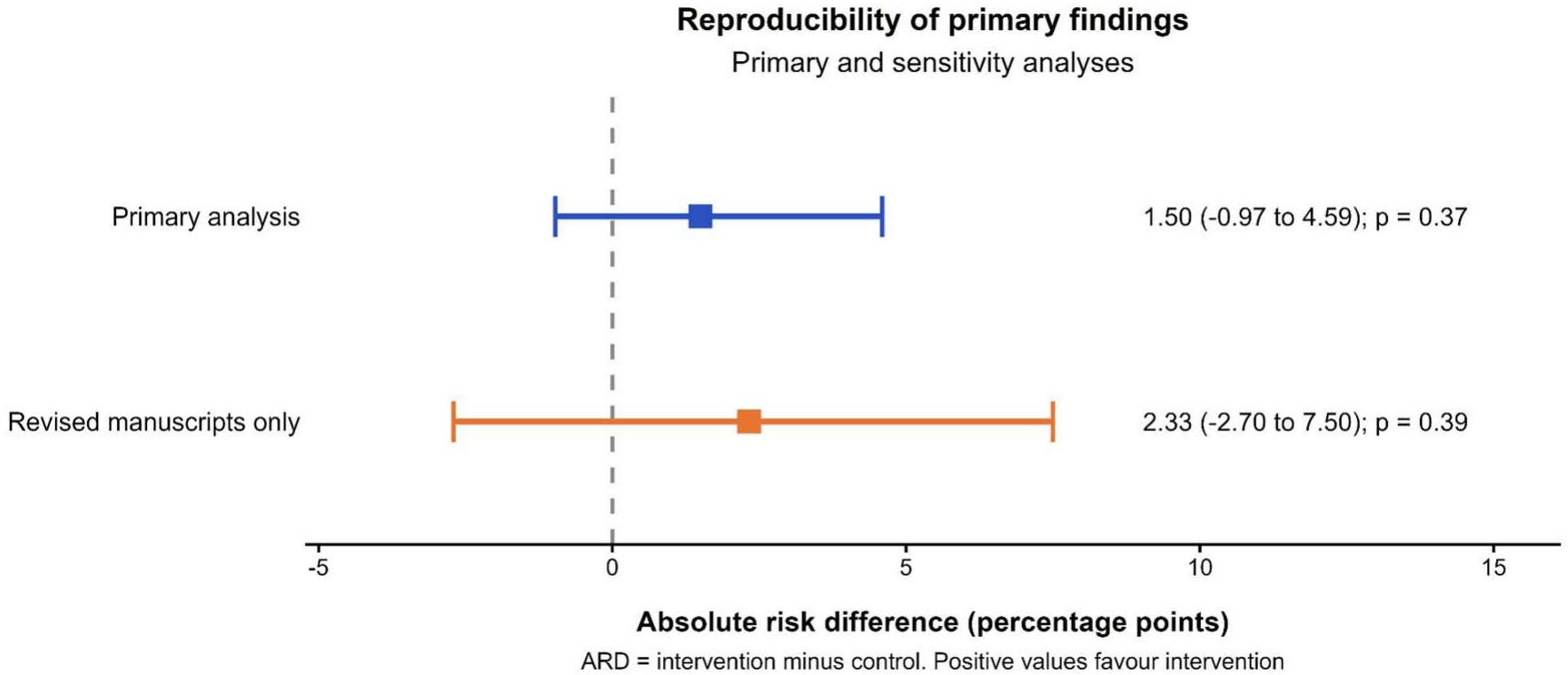
Effect of the open science checklist on the reproducibility of primary findings.

Following an ad hoc per protocol analysis, we considered only the set of manuscripts that were revised. Here, reproducibility of primary findings was achieved in 3.39% of the manuscripts (4 out of 118) in the intervention arm, compared to 1.06% in the control arm (1 out of 94). The ARD was 2.33 percentage points (95% CI, -2.70 to 7.50 percentage points, p = 0.39). See Table in Supplementary Materials, Annex 3, Table 1.

The remaining manuscripts could not be reproduced, mainly due to issues with data and code availability, completeness (i.e., data, code, or methods were only partially shared), and correctness (i.e., the code could not be executed successfully). See details of reproducibility assessment notes in Supplementary Materials, Annex 2.

### 3.3 Data and code availability

The secondary outcome was description of open data and/or open code in reproducible manuscripts (Table 2). Among five reproducible manuscripts (all were from BMJ Open), three were observational studies that provided open data. Two of those also provided their code sufficiently transparent and reproducible. The one observational study that provided data but not code could be reproduced because the methods were sufficiently described in the article and the analysis could be repeated using compatible software. Two of the five manuscripts that could be reproduced were systematic reviews with meta-analysis that provided data but not code. However, because they used relatively standard methods in the point-and-click software RevMan (http://revman.cochrane.org/), their meta-analyses could be reproduced. Notably, none of the reproducible manuscripts in this study were randomised controlled trials (RCTs).

**Table 2.** Description of open data and open code in each reproducible manuscript.

| **Study design** | **Journal** | **Study arm** | **Open data** | **Open code** |
|---|---|---|---|---|
| Systematic Review (with Meta-analysis) | BMJ Open | Intervention | 1 | 0 |
| Systematic Review (with Meta-analysis) | BMJ Open | Intervention | 1 | 0 |
| Observational | BMJ Open | Intervention | 1 | 0 |
| Observational | BMJ Open | Control | 1 | 1 |
| Observational | BMJ Open | Intervention | 1 | 1 |

For post hoc exploratory analysis, we described whether use of a checklist enhanced the practice of sharing by comparing open data and/or open code in revised manuscripts in each arm. First, we described where open data and open code were shared (Table 3). Only 33 of 212 revised manuscripts (15.57%) had open data, either within the article, as a supplement, or via an online repository. The remaining 179 studies (84.43%) did not share their data.

**Table 3.** Characteristic of open data and open code availability in revised manuscripts.

| **Characteristic** | **Intervention<br>N = 118<sup>1</sup>** | **Control<br>N = 94<sup>1</sup>** | **Overall<br>N = 212<sup>1</sup>** |
|---|---|---|---|
| Open data |  |  |  |
| Yes, in the article as text or supplement | 5 (4.24%) | 3 (3.19%) | 8 (3.77%) |
| Yes, in online repository | 15 (12.71%) | 7 (7.45%) | 22 (10.38%) |
| Yes, combination either available in text and/or as supplement and/or in repository | 2 (1.69%) | 1 (1.06%) | 3 (1.42%) |
| No, including via request or partly shared | 96 (81.36%) | 83 (88.30%) | 179 (84.43%) |
| Open code |  |  |  |
| Yes, in the article as text or supplement | 8 (6.78%) | 0 (0.00%) | 8 (3.77%) |
| Yes, in online repository | 6 (5.08%) | 2 (2.13%) | 8 (3.77%) |
| Yes, combination either available in text and/or as supplement and/or in repository | 1 (0.85%) | 0 (0.00%) | 1 (0.47%) |
| No, including via request or partly shared | 103 (87.29%) | 92 (97.87%) | 195 (91.98%) |

<sup>1</sup>n (%)

Code sharing was even less common. Only 17 of 212 revised manuscripts (8.02%) had open code, either as a supplement, within the article, or via online documentation. The remaining 195 studies (91.98%) did not share their code.

Second, we examined the availability of open data and open code in combination. Figure 3 illustrates the distribution of manuscripts across five categories of data and code availability in the intervention and control arms. Five manuscripts provided both data and code, of which two were successfully reproduced. The remaining three could not be reproduced because the specific datasets required to reproduce the primary findings could not be identified within the datasets provided online. The outcome assessors followed the information provided, such as a link to a website or supplementary material. In some cases these led to multiple datasets and it was not clear which data the authors had used, and in others the data could not be found. Twenty-eight manuscripts shared data only, while twelve shared code only. The majority of manuscripts classified as having unknown data and/or code availability were not evaluated because they had been rejected, withdrawn, or had expired.

**Figure 3.**
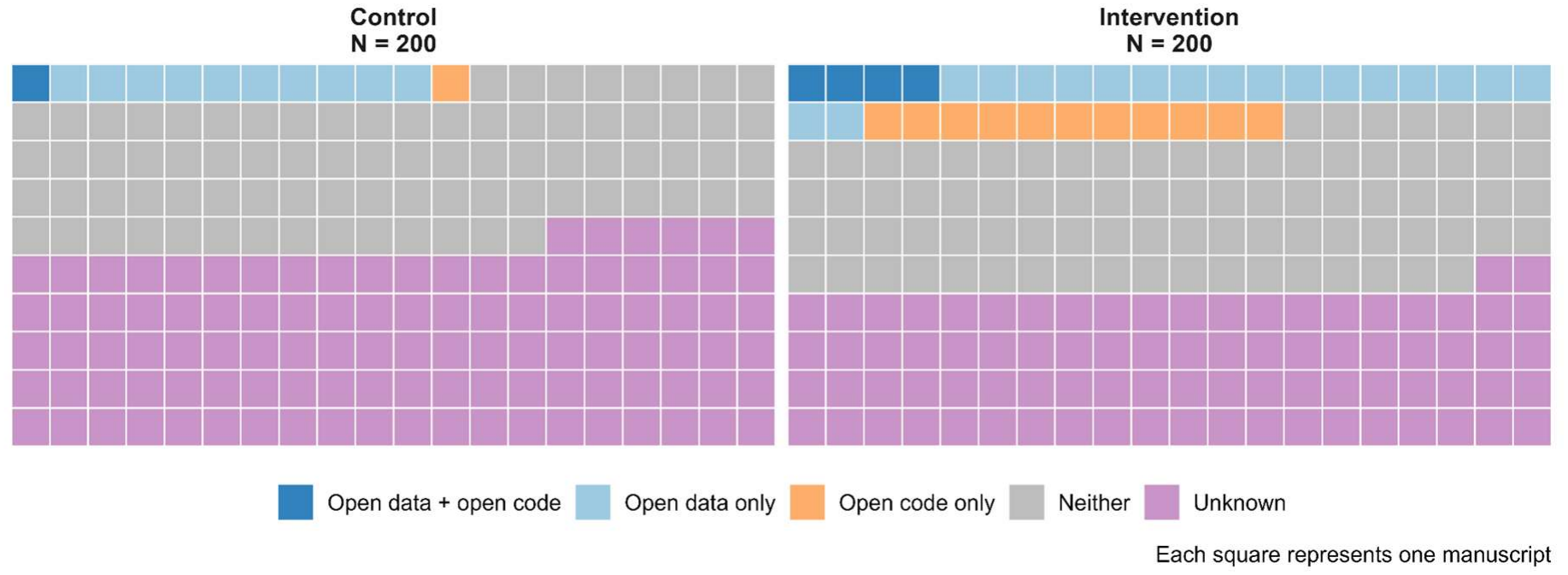
Open data and/or open code by study arm.

When the analysis was restricted to revised manuscripts, the proportion of open data and/or code was higher in the intervention arm (33/118, 28.0%) than in the control arm (12/94, 12.8%), with an absolute risk difference (ARD) of 15.20 percentage points (95% CI 4.29– 25.67; p = 0.007).

Across all manuscripts and not restricted to only revised paper, 33 of 200 manuscripts (16.5%) in the intervention arm had open data and/or open code, compared with 12 of 200 (6.0%) in the control arm. The ARD was 10.50 percentage points (95% CI 4.45–16.91; p = 0.001), indicating a higher proportion of manuscripts with open data and/or open code in the intervention arm. See Supplementary Materials, Annex 3, Table 2.

## 4 Discussion

### 4.1 Principal findings

Overall, only five studies could be reproduced which was substantially lower than anticipated based on our sample size calculation. We found no conclusive evidence that implementing an open science checklist in the peer-review process improved the reproducibility of research findings. Although the proportion of manuscripts sharing open data and/or open code was higher in the intervention arm, the estimated difference in reproducibility was small and the confidence interval did not rule out no difference. The main reasons for non-reproducibility were reproducibility failures, such as code that did not run successfully, and reproducibility barriers, including insufficient or absent sharing of data, code, materials, and methods.

### 4.2 Strengths and weakness of the study

A strength of this study is that we directly assessed whether research findings could be reproduced, rather than relying on data or code availability statements as a proxy for reproducibility. The randomised design was embedded within the routine editorial workflow of two biomedical journals, allowing us to evaluate the checklist under real-world editorial conditions.

Several limitations should be considered. First, reproducibility was assessed after the first revision rather than after final publication because of our limited study timeline. Authors may further improve data and code availability during subsequent revisions, as BMJ Group policies require data and code sharing at the publication stage. Therefore, the reproducibility of the final published articles could differ from that observed in this study. Nevertheless, the absence of data and code during the editorial process precludes peer reviewers and editors from checking whether analyses are reproducible.

Second, we did not assess the quality of shared data and code as a separate outcome. Therefore, we could not systematically determine whether available resources were sufficiently complete, documented, accessible, and usable. Third, our definition of reproducibility may have differed from that of other research groups and authors. We did not contact authors to clarify where data were stored, correct coding mistakes, or resolve potential errors in interpretation, and considered code errors as non-reproducibility. This approach may have been stringent, although contacting authors would not address the fact that most manuscripts did not proactively share data or code at all.

Fourth, the trial was conducted in two BMJ Group journals that promote open science practices, which may limit generalisability to other publishing settings. Finally, fewer manuscripts than planned could be assessed because many were rejected, withdrawn, or expired, reducing the statistical power to detect a difference between the intervention and control groups. Nevertheless, the very low absolute number of reproducible manuscripts highlights the substantial challenges in achieving reproducibility. Restricting the exploratory analysis of data and/or code sharing to revised manuscripts may also have introduced selection bias because resubmission occurred after randomisation. Although we also examined sharing among all randomised manuscripts, this does not eliminate potential selection bias in the revised-manuscript analysis. In the intention-to-treat analysis, manuscripts that did not proceed to outcome assessment were classified as not reproducible, although their reproducibility could not be directly assessed. This should be considered when interpreting the primary outcome.

### 4.3 Strengths and weaknesses in relation to other studies

We found that complete reporting may support reproducibility, even when code is not shared. Two of the systematic reviews with meta-analysis were successfully reproduced without code because the data and methods were sufficiently described in the tables and forest plots presented in the manuscripts. However, our study included a total of 22 systematic reviews, meaning that 20 were not reproducible. Reasons were that the study reports did not always contain the underlying data, or that the exact meta-analytic method was not clear from the report. Although *The BMJ* and *BMJ Open* require the use of reporting guidelines (https://authors.bmj.com/before-you-submit/reporting-guidelines/), including the Preferred Reporting Items for Systematic Reviews and Meta-Analyses (PRISMA) for systematic reviews [16], adherence to reporting guidelines may not be sufficient to ensure that all information required for reproducibility is provided. Despite the intervention feedback letters highlighting that systematic reviews rely on publicly available articles, most review authors did not provide data or code. This suggests that the way systematic reviews are reported may itself create barriers to open science practices [17–19].

Among the three reproducible observational studies, two provided both open data and open code. Observational studies often involve complex analytical workflows, including extensive data cleaning, variable transformation, adjustment for confounders, and multivariable statistical analyses. Yet we reproduced one study that did not provide its code, using the methods described in the article. This suggests that comprehensive methods reporting can support reproducibility even without the original code, particularly when analyses use no-code software. Comprehensive methodology may be available from other sources, such as a protocol or a prespecified statistical analysis plan in study registration [20, 21]. We explicitly asked about these materials in our feedback letters, but some authors replied that their studies were not preregistered because they were not clinical trials.

Three out of five manuscripts with both open data and open code were not reproducible, because datasets could not be found or easily used based on the link that the authors provided. This finding highlights that making data and code publicly available does not guarantee reproducibility if it is not well documented into a clear analytic pipeline.

Sometimes “open data” meant simply linking to a large, multi-faceted, existing public dataset, without any code, methods, or documentation to help outcome assessors understand how to get from the raw database to an analysis-ready dataset.

We did not find reproducible manuscripts from an RCT although clinical trials require data and code sharing [22]. A possible explanation could be that sharing RCT data raises concerns around patient privacy and confidentiality. As we did not pursue datasets available “by request” or in managed repositories, when data was not openly shared the analysis was not considered reproducible for the purposes of this study. This, however, aligns with well-documented barriers around access to data “by request only” or via difficult or expensive access to certain repositories [23–25]. Although privacy concerns can potentially be addressed through de-identification or proactive consent [26], authors may lack the knowledge, authority, or consent procedures needed to share participant-level data.

The proportion of data/code sharing in our trial was higher than that reported in another randomised controlled trial conducted in *BMJ Open* between 30 June 2017 and 16 March 2018, which evaluated the use of open data badges to encourage data sharing [27].

However, direct comparison between the studies should be made cautiously because the study interventions differed and they were conducted at different time points, during which policies and research practices have changed.

### 4.4 Meaning of the study: implications

Our findings highlight a distinction between encouraging open science practices and enabling authors to implement them. A checklist can make expectations explicit, but authors may still lack the resources or infrastructure, knowledge, motivation, or authority required to comply [28]. Furthermore, sharing data and code does not necessarily mean that they are sufficiently complete, well documented, fully accessible, and usable to reproduce the reported findings.

Journals could provide authors with guidance on preparing complete and accessible data and/or code, sharing data in machine-readable and interoperable formats (e.g. CSV or Excel rather than PDF), and protecting privacy when handling confidential data, for example through de-identification. Research institutions and funders could support researchers in adopting reproducible research practices by providing appropriate training, infrastructure, and practical assistance. Training could cover data management, de-identification of sensitive data, repository selection, and the preparation and sharing of research data and analytical code. Access to data stewards and research software support may further help researchers overcome practical barriers to sharing complete and reusable research materials. Authors should ensure that data and analytical code are sufficiently complete, accessible, and documented to support the reproduction of their findings. This includes sharing the specific datasets and code used to generate the reported results, describing analytical procedures and software dependencies, and verifying that the code can be executed using the shared materials. Authors could also consider checking the reproducibility of their findings before submission, for example through asking peers to double check or independent code review.

### 4.5 Unanswered questions and future research

Future research should evaluate whether stronger editorial requirements, combined with practical support for authors, improve both the availability and usability of shared research materials. Further studies could also assess reproducibility at final publication and examine whether improvements in data and code sharing translate into more reproducible findings. In particular, research is needed to identify effective approaches for sharing sensitive data while protecting participant privacy and confidentiality.

## 5 Conclusion

Our findings provide no conclusive evidence that implementing an open science checklist in the peer review process improved the reproducibility of research findings. Although the estimated effect suggested a small increase in reproducibility, uncertainty around the estimate means that the effect of the intervention remains inconclusive. Manuscripts with shared data and/or code were rare, despite explicit requests to share these resources. Moreover, even when data and/or code were shared, most were not sufficiently complete, documented, or usable to reproduce the reported findings.

## Supporting information

Annex 1

Annex 2

Annex 3

## Data Availability

The data and analytical code used in this study can be accessed via GitHub (https://github.com/ayudewi/rct_journals) or Zenodo (https://doi.org/10.5281/zenodo.25023574). To protect authors' privacy, original manuscript identifiers and any potentially identifying information were not made publicly available.

https://doi.org/10.5281/zenodo.25023574

## 6 Acknowledgement

We gratefully acknowledge Adrian Aldcroft, Editor-in-Chief of *BMJ Open*, for his support and helpful discussions during the study initiation.

## 7 Conflict of Interest

SS is a full time employee at BMJ Publishing Group but is not involved in editorial decision-making.

FN has no relation with any pharmaceutical company but received funding from the French National Research Agency (ANR-23-CE36-0006, for his work on research integrity), the French ministry of health, UKRI and the French ministry of research. He is a work package leader for the doctoral network MSCA-DN SHARE-CTD (HORIZON-MSCA-2022-DN-01 101,120,360), funded by the EU.

NJD is a co-investigator on the EU-funded OSIRIS project that funded this work (via the UKRI Horizon Guarantee Programme). He holds a UKRI Metascience Round 1 grant (UKRI1373) on the topic of code sharing in collaboration with *The BMJ*. His spouse is employed by Meta Platforms, Inc. and receives regular restricted stock grants as part of her compensation.

GG reports a paid employment relationship with Elsevier B.V. as of 1 Sept 2025.

MMGL, IS, and FN are a work package leader in the OSIRIS project (Open Science to Increase Reproducibility in Science). The OSIRIS project has received funding from the European Union’s Horizon Europe research and innovation program under the grant agreement No. 101094725.

APMD, MLR, CV, MV, KHT, MR, CL, IK and AFH declare no competing interest.

## 9 Supplementary materials

Annex 1: CONSORT 2025 reporting checklist

Annex 2: Reproducibility assessment notes

Annex 3: Additional Figure and Table

## 11 Ethical clearance

This study was approved by the Medical Ethics Review Committee of Amsterdam UMC (Medisch Ethische Toetsingscommissie, METC; METC number 2024.1046) and classified as a Niet-WMO study, meaning that it does not fall within the scope of the Dutch Medical Research Involving Human Subjects Act (WMO). The study was registered in the Amsterdam UMC register of processing activities (Verwerkingsregister) in compliance with the General Data Protection Regulation (GDPR). As specified in this registration, all authors and manuscript identifiers were de-identified before publication, and no original manuscript identifiers were reported in this paper. The study was conducted under a research agreement with BMJ Publishing Group.

## 12 CRediT authorship contribution statement

**Ayu Putu Madri Dewi**: Conceptualisation, Methodology, Software, Validation, Formal analysis, Investigation, Resources, Data Curation, Writing - Original Draft, Writing - Review & Editing, Visualisation, Supervision, Project administration. **Melissa L Rethlefsen**: Conceptualisation, Methodology, Investigation, Resources, Writing - Review & Editing. **Sara Schroter**: Conceptualisation, Methodology, Writing - Review & Editing, Project administration. **Florian Naudet**: Conceptualisation, Methodology, Resources, Writing - Review & Editing. **Constant Vinatier**: Conceptualisation, Methodology, Investigation, Resources, Writing - Review & Editing. **Nicholas J DeVito**: Conceptualisation, Methodology, Investigation, Resources, Writing - Review & Editing. **Monika Varga**: Investigation, Resources, Writing - Review & Editing. **Ka Hin Tai**: Investigation, Resources, Writing - Review & Editing. **Mathieu Repiquet**: Investigation, Resources, Writing - Review & Editing. **Cedric Lemarchand**: Investigation, Resources, Writing - Review & Editing. **István Kertész**: Investigation, Resources, Writing - Review & Editing. **Anne Floor Holtrop**: Investigation, Resources, Writing - Review & Editing. **Inge Stegeman**: Conceptualisation, Methodology, Writing - Original Draft, Supervision, Project administration, Funding acquisition. **Gowri Gopalakrishna:** Conceptualisation, Methodology, Investigation, Resources, Writing - Original Draft, Writing - Review & Editing, Supervision, Project administration. **Mariska Leeflang**: Conceptualisation, Methodology, Validation, Investigation, Resources, Writing - Original Draft, Writing - Review & Editing, Supervision, Project administration, Funding acquisition.

