## Supplementary material for "Effect of implementing an open science checklist during peer review on research reproducibility in biomedical journals: a randomised controlled trial": Annex 2

**Annex 2: Reproducibility assessment notes**

1. ***Operationalisation***

To operationalise the **reproducibility definition**, outcome assessors adapted their assessment approach according to the study design and the availability of data and code.

For studies sharing both data and code, assessors re-ran the analyses using the provided data and the software version reported in the manuscript. In these cases, results were expected to match exactly. When the original software was proprietary and unavailable to assessors, equivalent methods were implemented using alternative available software. For studies sharing only code, where the code generated the data (e.g. simulation studies), we followed the same approach and considered the generated data to be available for reproduction. Studies that included sufficient data in the main text of the manuscript to reproduce the primary findings were also considered reproducible.

Studies providing code but no data, where the data could not be retrieved through the code, the main text of the manuscript or an external link, were considered not reproducible. Similarly, studies providing data as a subset of a large repository without specifying which subset had been used were considered not reproducible when iterative attempts to identify and test possible subsets were unsuccessful.

For studies sharing data but no code, such as analyses conducted in point-and-click software, assessors repeated the analysis using the reported software or compatible software (e.g., RevMan for meta-analyses, <http://revman.cochrane.org/>), provided that adequate data were available in the article or its supplementary materials.

To enable reproduction of the analyses, code was expected to include the analytical steps in sequence. Code containing errors or failing to run because it was incomplete was not modified or reconstructed by assessors, and such studies were classified as not reproducible. By contrast, code that no longer ran because it relied on retired functions (beyond researchers fault) was updated using equivalent functions, provided that the analytical methods remained unchanged.

When the same data, code, and software versions were used, numerical results were expected to match. When different software or versions were used, small numerical differences were accepted, provided that the findings remained consistent in terms of rounded numerical values for effect estimates, direction of effects and statistical conclusions. Differences in presentation, such as table formatting or fonts, were disregarded.

2. ***Assessment notes***

The following provides details of the reproducibility assessment notes recorded by the outcome assessors. Original comments from the assessors were partially rephrased to protect manuscript confidentiality and remove potentially identifying information, such as GitHub links.

The assessment notes are provided alongside the dataset: <https://github.com/ayudewi/rct_journals> or <https://doi.org/10.5281/zenodo.25023574>.

| **Study ID** | **Open data** | **Open code** | **Reproducibility** | **Outcome assessors’ comments** |
| --- | --- | --- | --- | --- |
| 1 | No | No | No | - |
| 2 | No | No | No | - |
| 7 | No | Yes | No | Most of the data were publicly available, but the mortality data, which were core to the analysis, were not. |
| 12 | No | No | No | The data availability statement says that the data and annotated code are shared as supplementary material, but these were not present in the supplement. The sequencing accession number given for the sequencing data also did not lead to any record. |
| 13 | Yes | No | No | Data were available at the census bureau website, but it was not clear which dataset and there was no code. |
| 16 | No | Yes | No | - |
| 25 | Yes | Yes | No | The data were stated to be available via a link, but the link did not work. The code was shared as a PDF (SAS). |
| 27 | No | No | No | - |
| 30 | No | No | No | The data were stated to be held in a repository, but no link was provided. Access also requires approval and a signed agreement, so the data were not available to us. No code (SAS and Stata) was shared. |
| 32 | No | Yes | No | No public data could be found for the given website, from which the data were extracted, and the study did not link to them. Extracting the data again was not feasible. The other data used were either not available or only available for a fee to users in China. The code (STATA) was shared via GitHub. |
| 33 | No | No | No | Code and data both only available by request. |
| 34 | No | No | No | - |
| 39 | No | No | No | Data was partly shared, the rest of the data was available upon request. |
| 41 | No | Yes | No | Data was available upon request, while SPSS syntax (code equal to 5 lines) was shared in supplement. |
| 135 | No | No | No | Data available upon request and there was no R code information. |
| 137 | No | No | No | The data statement was not provided, code was in SAS but cannot be located. |
| 138 | No | No | No | - |
| 139 | Yes | No | No | Data was shared but could not be found. |
| 142 | No | No | No | Author claimed that data will be made available after publication |
| 143 | No | No | No | - |
| 145 | No | No | No | Data was available upon request, but no information about R code. |
| 146 | No | No | No | There was no data availability statement, no information about the code |
| 147 | No | No | No | Data available upon request. SPSS code was not provided. |
| 148 | No | No | No | - |
| 151 | No | No | No | - |
| 153 | No | No | No | Data was available by request only. There was no code (Mplus, SPSS). |
| 157 | No | No | No | - |
| 158 | No | No | No | Data generated or analysed during this study are included in this published article (any raw data). There was no code (SPSS). |
| 159 | No | No | No | Data was provided by request only. There was no code (R and SAS). |
| 162 | No | No | No | - |
| 163 | No | No | No | Data was not found. |
| 164 | No | No | No | - |
| 165 | No | No | No | Data was available by request and there was no code information. |
| 166 | No | No | No | Data was property of an institution, there was no code (SPSS). |
| 167 | No | Yes | No | R code was provided in supplement but data was available by request. |
| 168 | No | No | No | There was no information about data and code. |
| 170 | No | No | No | - |
| 172 | No | No | No | Data available on request, no code mentioned (SPSS) |
| 174 | No | No | No | Data available on request, no mention of code (SPSS and R) |
| 176 | No | No | No | - |
| 178 | No | No | No | Data available through application to a third party. No mention of code availability (STATA). |
| 179 | No | No | No | Data available under request. No mentions of a statistical code (SPSS). |
| 180 | Yes | No | Yes | The data were stated to be available in the article and supplement, but no separate dataset was shared and no code was mentioned (STATA). The analysis was reproduced by manually copied data in the article to RevMan. |
| 181 | No | No | No | Data was available by request, but there was no mention of code sharing (SPSS). |
| 182 | No | No | No |  |
| 186 | No | No | No | - |
| 187 | No | No | No | - |
| 188 | No | No | No | No data was available due to ethics restrictions, and there was no analysis code (SPSS). |
| 193 | No | No | No | It was needed to register an account to access the data. |
| 197 | No | No | No | Data was available by request, and there was no R code. |
| 200 | No | No | No | - |
| 201 | No | No | No | Data was available by request, and there was no R code. |
| 202 | No | No | No | Data was available by request, and there was no R code. |
| 204 | No | No | No | - |
| 205 | No | No | No | Data was available by request, and there was no R code. |
| 208 | No | No | No | Data was available by request, and there was no SPSS syntax. |
| 209 | Yes | No | No | Code was available by request only. The relevant data appeared to be obtainable but failed to locate them as this was in a non-English website, and analysing them reliably would have required extensive data management and translation, which was not feasible. |
| 210 | No | No | No | - |
| 212 | No | No | No | Data was available by request, and there was no R code. |
| 219 | Yes | No | No | This was a Delphi study, so its inclusion in the reproducibility assessment was somewhat unusual, but a reproduction was attempted. No code was available, as the analysis was performed in Excel. All available methods for calculating quartiles in Excel were tried. In the first Delphi round, the reported number of items passing the inclusion threshold could not be reproduced. |
| 222 | Yes | Yes | No | The data were available in a repository. The code (STATA) was stated to be shared as a supplement, but it was not present in the supplementary material. |
| 225 | No | Yes | No | Data were available on request. Code (SPSS, Mplus) was shared on OSF. |
| 226 | No | No | No | - |
| 227 | No | No | No | Data was available by request. There was no code (R and SPSS). |
| 228 | No | No | No | - |
| 230 | No | No | No | Data was available upon request, code claim to be shared on OSF but there was no link to it (R). |
| 231 | No | No | No | - |
| 232 | Yes | No | No | Data was provided as a supplement. There was no R code. |
| 233 | No | No | No | - |
| 234 | No | No | No | Data were available on request only. No code was shared (EpiData and SPSS). |
| 235 | No | No | No | Data were available on ‘reasonable request’ only. No code was shared (SPSS). |
| 237 | No | No | No | The unit record data were stated to be obtained with permission from the Health department. The code was not mentioned, and the software used was not stated. |
| 238 | Yes | No | No | Data was shared as a PDF in the supplement. No code was shared (SPSS). |
| 242 | No | No | No | Data were available on request only. No code was shared (SPSS and R). |
| 243 | No | No | No | Data were available on request only. Code was not mentioned (R). |
| 245 | Yes | No | No | - |
| 250 | No | No | No | Data were available on request only. Code was not mentioned (SPSS). |
| 253 | Yes | No | No | Data were freely available via the project organisation, but access requires a request to the database, completion of training and a signed data use agreement. |
| 254 | Yes | No | No | The data could not be used: a spreadsheet had been copied into a PDF across multiple pages. Code was not shared (Stata). |
| 255 | No | No | No | Data and code were available from the authors on reasonable request only. |
| 260 | No | No | No | The regression results could not be reproduced exactly, but were approximately the same. The data were not shared, although the text states otherwise. The data reported in the text had already been analysed and were not raw data. |
| 261 | No | Yes | No | Code (SPSS) was openly available on OSF. Data were available on request only, because the team was still analysing the dataset. The authors stated that, after completion of the study and these analyses, the fully de-identified dataset would be released as an open scientific use file. |
| 262 | Yes | No | No | Data were available on request but there was some detail in the supplement, but not in a usable form. Code (Python) was used only to create a heat map and was not shared. |
| 263 | No | No | No | Data were available on request. Code was not mentioned (STATA). |
| 265 | Yes | No | No | Data was extracted from the forest plot. An attempt to reproduce the analysis gave different results. |
| 266 | No | No | No | Data were available on request. Code was not mentioned. |
| 268 | No | No | No | The data and code were stated to be in the supplement, but they have not been found so far. |
| 269 | No | No | No | Data were available on request from a repository and from the author. Code was not mentioned (R). |
| 270 | No | No | No | Data were available on request from the author. Code was not mentioned (R). |
| 271 | No | No | No | - |
| 272 | No | No | No | - |
| 273 | No | No | No | Data were accessible with restriction as they were individual patient data. There was no mention of code (Python). |
| 274 | No | No | No | Data was restricted and there was no code (STATA). |
| 275 | No | No | No | - |
| 277 | No | No | No | Data was available by request, there was no code. |
| 278 | No | No | No | - |
| 280 | No | No | No | There was no code (SPSS) |
| 281 | No | No | No | Data will be available upon request. |
| 283 | No | No | No | - |
| 284 | No | No | No | Data was available by request. |
| 285 | No | No | No | - |
| 286 | No | No | No | - |
| 287 | No | No | No | - |
| 288 | No | No | No | - |
| 289 | Yes | No | No | Data can be downloaded through registration, but it was not ready to use. |
| 291 | No | No | No | - |
| 292 | No | No | No | - |
| 293 | Yes | No | Yes | The first forest plot in the paper was reproduced by checking the data points from each included study and using the same methods as described by the authors. The result was very close to the reported one, with small differences likely due to rounding of the values reported in the papers, and the overall result was reproduced. |
| 294 | No | No | No | There was nothing (data/code) to share from the article. |
| 295 | No | No | No | Data was available on request, no code was provided (SPSS). |
| 297 | No | No | No | Data was on request, SPSS code was not provided. |
| 299 | No | No | No | - |
| 300 | No | No | No | Data was available on request, SPSS syntax was not provided. |
| 301 | Yes | No | No | The primary outcome was taken to be the first listed “Main outcome”, hospital length of stay. The meta-analysis was re-created in RevMan, but one of the included articles could not be accessed, so its effect size could not be extracted directly. |
| 305 | No | No | No | Data was available on request, no code was provided (STATA). |
| 313 | Yes | No | No | There was no code and methods were partly described. |
| 314 | No | No | No | Data was available on request, no code was provided (SPSS). |
| 316 | No | No | No | Summary of data was provided, but not the raw dataset. |
| 317 | No | No | No | Data was available on request, no code was provided (SPSS). |
| 320 | No | No | No | - |
| 321 | No | No | No | - |
| 322 | No | No | No | - |
| 324 | No | No | No | - |
| 327 | No | Yes | No | Data was not shared. Python code was shared via GitHub. However, the JASP and R code were not shared. |
| 330 | No | No | No | Data was available on request, no code was provided (SPSS). |
| 333 | No | No | No | Data was available on request, no code was provided (STATA). |
| 335 | No | No | No | - |
| 336 | No | No | No | - |
| 337 | No | No | No | - |
| 340 | No | No | No | Data was not shared, SPSS code was not provided. |
| 341 | No | No | No | - |
| 342 | No | No | No | Data was not shared, there was no code. |
| 343 | No | No | No | Data was available by request, there was no code. |
| 344 | No | No | No | - |
| 348 | No | No | No | - |
| 353 | No | Yes | No | Data was available by request only, code was shared in supplement (SPSS and STATA). |
| 354 | Yes | No | No | The COVID-19 data were available from a public repository, but the exact dates of the policy interventions used in the models were not reported. It was therefore not possible to reproduce any of the difference-in-differences (DID) models. |
| 355 | Yes | No | Yes | The primary linear regression and the related F-test were reproduced in Python. The ordinary least squares (OLS) regression gave parameter estimates that were very close to, but not exactly the same as, those reported, and the F-test result was reproduced exactly. |
| 358 | No | No | No | Data was available on request, no SPSS code was provided. |
| 360 | No | No | No | Data was available on request, no SPSS code was provided. |
| 361 | No | No | No | - |
| 363 | No | No | No | The data were stated to be available in a public repository. The availability statement gave a link to the database and an authorisation code that had facilitated access for one author, and directed further requests to the corresponding author. Code sharing was not mentioned (R). |
| 366 | No | No | No | The data were held behind an account-based access system. Access had not yet been obtained, so it was unclear whether the data could be retrieved. There were also concerns regarding the code. |
| 368 | No | No | No | There was no data and no code (SPSS). |
| 369 | Yes | Yes | No | Access to the data required creating an account and locating the relevant files, and it was not clear which ones were the correct ones to use. The code appeared well documented and well structured. One assessor was able to run the first part of the script, but the script then required additional datasets, and it was not clear where these were supposed to come from. A second assessor independently reached the same conclusion. |
| 370 | No | No | No | - |
| 371 | Yes | No | No | The methods were unclear. It could not be determined how the healthy living score was calculated, in particular what the dependent variable of the logistic regression used to construct the score was. |
| 373 | No | No | No | - |
| 375 | No | No | No | Data was available by request, and there was no code (MedCalc). |
| 378 | No | No | No | There was no data and no code (SPSS). |
| 380 | No | No | No | Data was available upon request, there was no code (SPSS) |
| 381 | Yes | No | No | An attempt was made to match the reported incidence numbers for 2021 using the public dashboard, but even these could not be matched, so the reproduction was stopped at that point. |
| 382 | Yes | No | No | - |
| 383 | No | No | No | - |
| 384 | Yes | No | No | Data was claimed to be available but cannot be located. There was no code (SPSS). |
| 385 | No | No | No | Website for non English speakers. |
| 386 | No | No | No | Raw data was not shared although the authors claimed to share the data on the article, but this was already the analysis results. Code was not shared (SPSS). |
| 387 | No | No | No | Data was available upon request, no STATA code. |
| 388 | No | No | No | The authors stated that the participants of this study did not give written consent for their data to be shared publicly. There was no code. Analysis was in Excel. |
| 390 | No | No | No | Data was available upon request, no SPSS syntax. |
| 394 | No | No | No | There was no information regarding the data. Code was not mentioned. Analysis was in SPSS/WIN22.0 |
| 396 | No | No | No | Data was by request. Code was not shared (STATA). |
| 397 | No | No | No | Data was by request, and code was not shared. |
| 399 | No | Yes | No | Data was available upon request, there was STATA code. |
| 401 | No | No | No | Data was upon request, code was not shared (SPSS). |
| 402 | No | No | No | - |
| 403 | Yes | No | No | Data were openly available on Google Drive. The code (SPSS) was stated to be on the same drive, but the code folder contained no accessible files. |
| 404 | No | No | No | Data was upon request, and R code was not shared. |
| 405 | No | No | No | - |
| 406 | No | Yes | No | Data was available by request. Code was shared (SPSS) |
| 410 | No | No | No | - |
| 411 | No | Yes | No | Data was shared by request, while SPSS syntax was provided as a supplement. |
| 412 | No | No | No | - |
| 415 | No | No | No | - |
| 417 | No | No | No | Data was upon request. |
| 419 | No | No | No | - |
| 422 | No | No | No | Data was upon reasonable request. |
| 424 | No | No | No | - |
| 425 | No | No | No | Data was upon reasonable request. |
| 427 | No | No | No | Data was upon reasonable request. |
| 429 | No | No | No | Data was upon reasonable request. |
| 435 | No | No | No | Data available upon request, no code information (SPSS). |
| 436 | No | No | No | Data available upon request, no code information (R) |
| 439 | No | No | No | - |
| 440 | No | No | No | Data by request, no mention of code (SPSS). |
| 442 | Yes | No | No | The data were available, but locating them required searching for several files online, without clear guidance on which ones to use, so there was a high chance of error. |
| 443 | No | No | No | Data was upon request, R code was not mentioned. |
| 445 | No | No | No | Data was upon request. Code was not available (STATA, Graph Pad). |
| 447 | No | No | No | - |
| 449 | No | No | No | - |
| 452 | No | No | No | - |
| 453 | No | No | No | Data was upon request, no code in R. |
| 454 | Yes | No | No | Data were available online. Code was shared on request only (R). |
| 456 | Yes | No | No | Data were claimed to be available within the article or in the supplement, but these were not raw data. Code was not mentioned (R). |
| 457 | No | No | No | Data was by request, SPS syntax was not shared. |
| 458 | No | No | No | - |
| 461 | No | No | No | - |
| 462 | Yes | Yes | Yes | Data and code (R) were openly available on GitHub and OSF. |
| 463 | No | No | No | Data was by request. |
| 466 | No | No | No | No data sharing statement. SPSS syntax was not shared. |
| 467 | No | No | No | Data and code could not be located (R code). |
| 468 | Yes | No | No | The reproduction was attempted in Python. The first model, using SIRI, which was mentioned as the primary outcome, was taken as the primary analysis. All the data were extracted from NHANES and prepared, but the generalized additive models could not be replicated because the report did not give enough detail, in particular on the splines used for smoothing, which were not mentioned. In addition, the inclusion and exclusion criteria could not be matched exactly, although the resulting sample was very close to the reported one. |
| 470 | No | No | No | There was no code at all. |
| 472 | Yes | Yes | Yes | The analysis was reproduced in Python because SAS was not available. At first the translated model was not an exact equivalent, but the main model gave similar results, with small differences probably due to the differences in methods. The main data had been taken down by the US government, but an archived copy was used. |
| 473 | No | No | No | Contained coding data from qualitative outcomes. There was no data and no code. |
| 474 | No | No | No | Data was by request. No SPSS code. |
| 476 | No | No | No | Data was upon request, and code was not shared (R and STATA). |
| 477 | Yes | No | No | The data was from WHO dashboard, but no query information was reported (indicator, countries and years), so the specific data used could not be identified. It was also unclear which analysis should be taken as the primary outcome. The models were run with Joinpoint, which is Windows-only software, so it was uncertain whether they could be re-run. |
| 482 | No | No | No | Data was by request, no code was shared (STATA, SPSS). |
| 485 | No | No | No | Data was by request, no SPSS syntax was shared. |
| 486 | No | No | No | Data was by request, and code was not shared (SPSS). |
| 489 | No | No | No | Data was by request, code was not mentioned at all. |
