## Supplementary material for "Effect of implementing an open science checklist during peer review on research reproducibility in biomedical journals: a randomised controlled trial": Annex 3

**Annex 2: Additional Figure and Table**

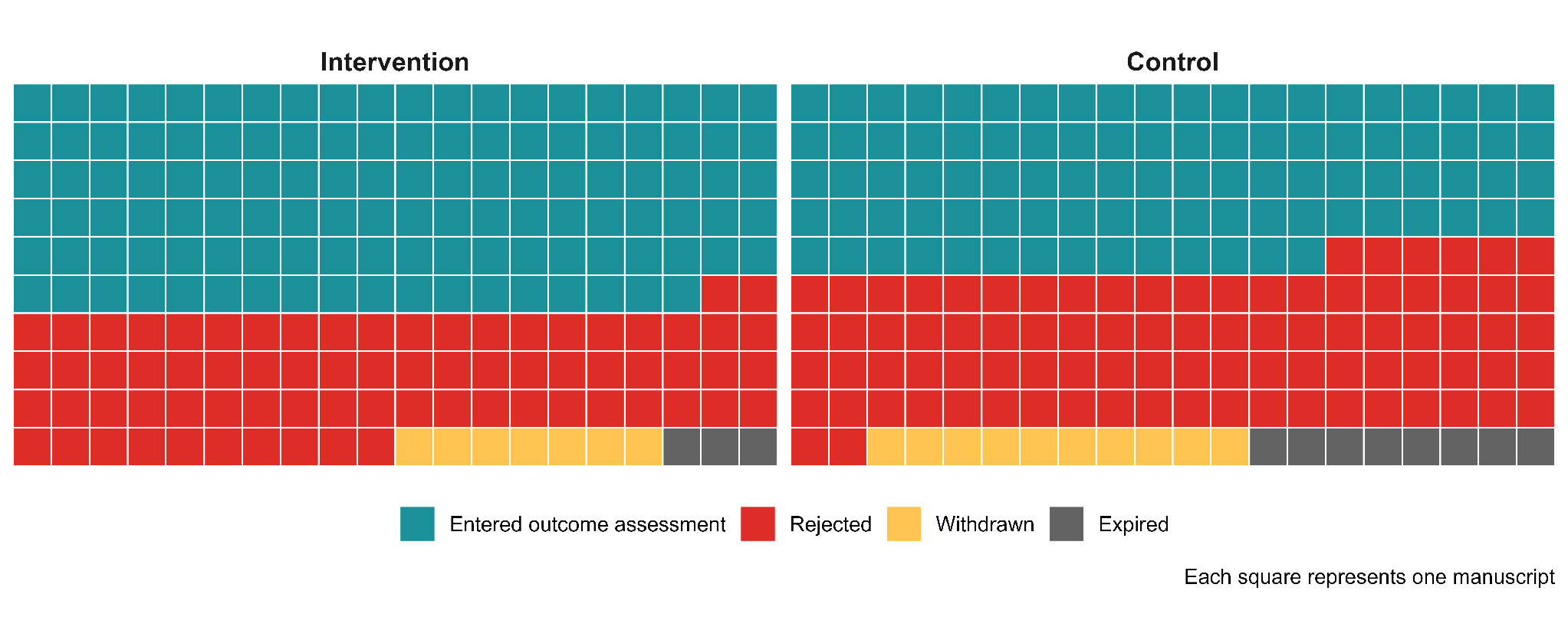

*Figure 1 Distribution of manuscript status in each arm*

*Table 1 Absolute Risk Difference (ARD) of reproducibility of primary findings*

| **Analysis** | **Intervention**  **n/N (%)** | **Control**  **n/N (%)** | **ARD (95% CI)**  **percentage points** | **P-value** |
| --- | --- | --- | --- | --- |
| Primary analysis | 4/200 (2.00%) | 1/200 (0.50%) | 1.50 (-0.97 to 4.59) | 0.37 |
| Revised manuscripts only | 4/118 (3.39%) | 1/94 (1.06%) | 2.33 (-2.70 to 7.50) | 0.39 |

*Table 2 Absolute Risk Difference (ARD) of data and/or code sharing practices*

| **Analysis** | **Intervention**  **n/N (%)** | **Control**  **n/N (%)** | **ARD (95% CI) percentage points** | **P-value** |
| --- | --- | --- | --- | --- |
| Revised manuscripts only | 33/118 (27.97%) | 12/94 (12.77%) | 15.20 (4.29 to 25.67) | 0.007 |
| All manuscripts | 33/200 (16.50%) | 12/200 (6.00%) | 10.50 (4.45 to 16.91) | 0.001 |
